# Digital Mobility Measures Detect Progression in Prodromal Parkinson’s: Implications for Clinical Trials

**DOI:** 10.64898/2026.12.17.26370047

**Authors:** Aviv Ziv, Noa Levanon, Ran Vacknin Greenblat, Gili Raushbach, Avner Thaler, Roy N Alcalay, Michael C Brumm, David-Erick Lafontant, Christopher S Coffey, Andrew Siderowf, Ritu Kapur, Erin Rainaldi, Uma Vaidyanathan, Emily Flagg, Mark Frasier, Catherine Kopil, Yuge Xiao, Tanya Simuni, Kenneth Marek, Anat Mirelman

**Affiliations:** Laboratory for Early Markers of Neurodegeneration, Neurological Institute, Tel Aviv Sourasky Medical Center, Tel Aviv, Israel; Gray Faculty of Medicine and Health Sciences, Tel Aviv University, Tel Aviv, Israel; Sagol School of Neuroscience, Tel Aviv University, Tel Aviv, Israel; Movement Disorders Unit, Neurological Institute, Tel-Aviv Medical Center, Israel; Department of Neurology, Columbia University Irving Medical Center; Department of Biostatistics, College of Public Health, University of Iowa, Iowa City, IA, USA; Department of Neurology, University of Pennsylvania Perelman School of Medicine; Philadelphia, PA, USA; Bridge Analytics, San Francisco, CA, USA; Institute for Neurodegenerative Disorders, New Haven, CT, USA; Michael J Fox Foundation for Parkinson’s Research, NY, NY, USA; Department of Neurology, Northwestern University Feinberg School of Medicine, Chicago, IL, USA

## Abstract

**Background:** Digital mobility measures have been used to identify subtle motor changes in early Parkinson’s disease (PD) however there is lack of evidence on their ability to identify progression in the prodromal stage.

**Objectives:** To test whether a wearable-derived Digital Proximity Index (DPI) tracks motor progression and is more sensitive than the gold-standard clinical outcomes.

**Methods:** Lower-back 24/7 accelerometry was collected from 532 biologically defined (NSD-ISS-staged) prodromal, healthy controls (HC) and clinically diagnosed persons with PD. An L2-regularized logistic regression discriminated early PD (≤2 years) from HC using 117 features, yielding the digital index score. DPI was compared between NSD-ISS stages and over time. Association to neuronal deficits and implications for sample size were examined.

**Results:** Median DPI rose monotonically across NSD-ISS stages (p<0.001) distinguishing HC from prodromal stage (p≤0.042), whereas MDS-UPDRS-III remained unchanged until clinical diagnosis. DPI correlated inversely with DaT binding (r =−0.23, p=0.005). Among 72 prodromal participants with a one-year follow-up, DPI increased by +6.1 points in prodromal participants versus no comparable drift in HC (-0.9 points/year). As a single endpoint, the digital index required approximately one-third of the per-arm sample needed by MDS-UPDRS-III to detect 30% slowing of progression at 80% power.

**Conclusions:** Passively recorded mobility measures, summarized as a single composite score, are more sensitive than standard clinical assessment in the prodromal stage of PD and capture disease progression. Sample size analyses showed that this digital endpoint requires fewer participants to assess motor progression than traditional clinical outcomes supporting the potential integration in disease-modifying trials.

## Introduction

Parkinson’s disease (PD) is a progressive neurodegenerative process unfolding across decades before the emergence of clinical motor features^1,2^. Foundational to this framework is the Braak staging hypothesis^3^, which proposed a caudo-rostral ascent of α-synuclein pathology offering a neurobiological scaffold for the heterogeneous non-motor symptoms that precede motor dysfunction by years or even decades. The prodromal phase of PD, spanning initial pathology to clinical diagnosis, has become a research priority as the field shifts toward earlier intervention and disease-modifying strategies.

Identifying early clinical markers has been a challenge. Patients themselves typically recognize the signs only in retrospect^4^. Clinical presentation is heterogeneous in markers and their timing. The gold standard clinical outcome assessment, the Movement Disorder Society Unified Parkinson’s Disease Rating Scale (MDS-UPDRS) lacks sensitivity in prodromal disease^5^. To overcome this, the MDS research criteria combine risk and prodromal markers into a single likelihood-ratio-based probability of prodromal PD^1^. Individual prodromal signs or risk raise the likelihood ratio modestly. The presence of hyposmia, constipation and depression increase the odds of prodromal PD ∼6-fold and observation of polysomnography-confirmed RBD ∼130-fold^1^. Nonetheless, this research grade tool showed limited sensitivity to progression of signs and symptoms^1,6–8^.

The identification of aggregated alpha synuclein in CSF and skin biopsies using seed amplification assays (SAA) was a significant breakthrough. Several staging systems were proposed^9,10^. The recently proposed neuronal alpha-synuclein disease (NSD-ISS) research staging system defines the pathology as the core of the disease through a continuum by α-synuclein pathology, dopaminergic dysfunction, clinical signs, and functional impairment degrees^10–12^. However, molecular biomarkers are limited as population screening tools, and five-year Parkinson’s Precision Medicine Initiative (PPMI) data show most prodromal participants remain at baseline stage. Transitions are almost entirely driven by motor worsening^13^ and the ranking scale based classification is unable to fully capture the temporal dynamic in motor and non-motor function that characterize disease progression.

These gaps have driven growing interest into objective, continuous, and remotely acquired digital measures derived through active or passive monitoring^14^. These tools can potentially detect subtle functional decline at scale, track it across prodromal stages, and support more accessible, ecologically valid early PD identification. Accumulating evidence demonstrates that continuous daily-living gait data from wearables distinguishes PD from controls, correlates with severity, and tracks progression, whether analyzed through single interpretable features or machine-learning models^14–19^. Signals preceding diagnosis have been described in genetic carriers of mutations associated with PD^20^, in isolated RBD^21^, and in population cohorts up to seven years before diagnosis^22^. Exploratory analyses in early PD also shows that digital technology composite scores may detect changes in motor performance over time, underscoring the potential of these tools as sensitive and scalable measures of disease progression and treatment response^23,24^. However, there is no consensus on which features or composite measures to use, and no continuous digital measure has been validated as a progression marker in a biologically staged prodromal PD cohort.

Our goals were to (i) assess whether mobility features could distinguish prodromal stages classified by NSD-ISS, (ii) explore the sensitivity of mobility metrics to detect changes over time and (iii) calculate the required sample sizes to demonstrate potential benefits in randomized neuroprotective trials for digital versus conventional clinical outcomes. We hypothesized that machine-learning analysis of daily-living mobility can detect subtle prodromal motor changes, distinguish stages, and track progression more sensitively than clinical tools, resulting in lowering sample size of participants required in trials.

## Methods

This study combined digital mobility data from participants from two longitudinal studies: The Parkinson’s Precision Medicine Initiative (PPMI)^25^ and BeaT-PD cohorts^26,27^. PPMI gait-substudy participants included healthy adults (HC), individuals diagnosed with Parkinson’s-disease (PD) and biologically-staged prodromal participants (NSD; non-NSD, 2a, and 2b). Non-NSD participants are individuals with hyposmia or RBD but negative to SAA while NSD stages 2a and 2b are defined by a positive SAA test while presence of dopaminergic dysfunction distinguishes stage 2b from 2a. The BeaT study contributed data from HC and participants diagnosed with PD. PPMI (NCT04477785) and its Gait sub-study were approved by each site’s institutional review board and BeaT by the Tel Aviv Sourasky Medical Center Helsinki Committee (204-16TLV). All participants provided written informed consent. Both studies used the same digital device (Axivity AX6, York, UK; 100 Hz) which was secured to the lower back (L4–5) for 7 days of passive continuous recording. Data were saved on the device, downloaded and processed by a central site. Clinical phenotyping was obtained from both studies including age, sex, the MDS-UPDRS-Parts I–III, University of Pennsylvania Smell Identification Test (UPSIT), Dopamine Transporter (DAT)-SPECT, and NSD-ISS status. Cohort size was determined by all eligible participants with available recordings. After merging, the analytic cohort comprised 60 HC, 270 PD participants, and 159 prodromal participants in NSD stages non-NSD, 2a and 2b; 43 further prodromal participants (Table S2) contributed to DPI calibration only. The HC-PD union (n=330) is referred to as the reference cohort throughout. For each participant, the chronological first recording was selected for model fitting and for all per-participant cross-sectional comparisons. For longitudinal analysis either all visits or first and last visits were used.

### Digital Proximity Index Formation

The Digital Proximity Index (DPI) model was developed as a classifier discriminating HC from diagnosed PD. Pre-processing was fitted on the reference cohort, the classifier was trained on HC versus early PD (disease duration ≤ 2 years; 60 HC, 170 PD) and then transformed to derive a Digital Proximity Index (DPI) for the prodromal participants. The model was built in four sequential stages: (i) a fixed pre-processing pipeline, (ii) a two-stage feature selection reducing the inputs, prioritized for both HC-versus-early-PD discrimination and test–retest reliability, (iii) fitting the canonical DPI classifier on those features, and (iv) scoring any visit and calibrating the raw scores onto a 0–100 DPI scale.

Device recordings were processed with the MobGap pipeline^28^, which identifies walking bouts and extracts validated gait and mobility metrics, using MATLAB^29^. After processing, the data included 1,241 mobility features spanning different bout durations and aggregation metrics. Features missing in at least half of the reference cohort were dropped. Remaining features were imputed using the per-feature median computed from the reference cohort, with the same imputation values applied to all participants. Near-zero-variance columns (reference-cohort standard deviation [SD] < 10^−10^) were removed, leaving 1,144 features. Each feature was regressed on age within the reference cohort, and all visits were replaced by their residuals from this fit. Features were non-linearly normalized using a quantile transformer fitted on the reference cohort and applied to all rows.

Feature selection was performed on the pre-processed reference cohort. Features with a cohort-offset effect size |Cohen’s d| > 0.8 computed on the HC first recording, were dropped, leaving 977 features. The remaining candidates were ranked by a score that combines each feature’s separation of HC from early PD with its test–retest reliability in HC. The top 117 were retained and held fixed for all downstream analyses. An L2-regularized logistic regression was then fit on the HC versus early-PD cohort using the selected features. The logit of the L2-regularized logistic regression was used as the raw DPI score. Scores were linearly anchored (reference HC median → 0, early PD median → 100, unbounded), then linearly rescaled so that the minimum and maximum of first-visit scores within a Tukey (k = 1.5) interquartile range, map from 0 to 100, with all values outside this range clipped to the limits. This process created a scoring which expresses how closely a person’s everyday mobility resembles that of people with PD rather than that of HC (Supplementary Methods S1).

Performance metrics (LOSO AUC, accuracy, and silhouette scores) were calculated on the reference cohort. The feature space was visualized in two dimensions (Supplementary Methods S1).

### Statistical Analysis

#### Between Group Comparison

Comparison of DPI values across all PPMI participants was performed using a Kruskal–Wallis H-test with effect size reported as ε^2^. Pairwise comparisons across all group pairs were two-sided Mann–Whitney U tests. Baseline Pearson correlations (Spearman as sensitivity) between DPI or MDS-UPDRS-Part-III and putaminal DaT striatal-binding-ratio (SBR) were evaluated. Normal or deficient DaT were classified from the baseline DaT-SPECT scan, using the NSD-ISS operational criterion of a lowest-putamen SBR below 75% of the age- and sex-expected value^10^. Correlations were also computed within each NSD stage and, across pooled prodromal participants, as partial correlations on stage-residualized variables. First-recording DPI was compared between the two groups in non-NSD participants with a Mann–Whitney U test.

#### Progression Phase Shift Scaling

For longitudinal analyses, both recordings were required to have ≥4 valid wear-days and recordings with more than 20% of model features missing (failed feature extraction) were excluded. To assess difference in metrics based on staging, DPI and MDS-UPDRS-Part-III group medians were stage-normalized to a common 0–100 scale by anchoring the HC median at 0 and the PD median at 100 so that DPI and MDS-UPDRS-Part-III could be displayed on the same axis. For each stage, each endpoint’s raw value distribution was compared to the HC distribution with an unpaired two-sided Mann-Whitney U test. Stage-normalized DPI was compared with stage-normalized MDS-UPDRS-Part-III using a two-sided Wilcoxon signed-rank test, with both endpoints normalized to the HC and PD medians.

#### Progression and NSD stage transitions

Progression was computed as the raw change between the first and last recording of every prodromal participant with recordings ≥4 valid wear-days and no more than 20% of model features missing (n = 72). No outlier filter was applied. Participants were grouped by baseline and final-visit NSD stage and displayed as a Sankey diagram. Change among stage-stable participants was tested using Wilcoxon signed-rank test. Stage transitions were classified as forward or reverse along the NSD ordinal scale and their direction was compared with the sign of the accompanying ΔDPI.

#### Sample Size Analysis

We used DPI scores from the PPMI gait sub-study participants, and MDS-UPDRS-Part-III and DaT SBR from the broader PPMI clinical cohort. All three endpoints were restricted to NSD-ISS 2a and 2b, evaluated on a common one-year after baseline, direct-measurement basis, without annualization or extrapolation. A total of 44 participants had both time frame recording. DPI change in HC with repeat recordings was regressed on the inter-visit interval to serve as reference. Residual SD was obtained from an ANCOVA regressing the follow-up value on the baseline value.

Sample size analysis assumed 30% slowing of progression at 80% power with one-sided alpha = 0.10. We calculated them for each endpoint alone and for co-primary disjunctive designs where joint power was computed under a bivariate-normal model for the two endpoints’ standardized test statistics, with each endpoint tested at α = 0.10 one-sided, corresponding to the conventional disjunctive Type I allowance, using the empirical Pearson correlation (ρ) between the endpoints’ one-year changes for each pairing. A two-year projection analysis was performed by which MDS-UPDRS-Part-III and DaT change measured over 2 years and DPI was projected with a range of empirical and theoretical DPI SD ratio compared to 1-year (flat, MDS-UPDRS-Part-III matched, +40%, and linear stress-test) and correlation with DaT (observed, MDS-UPDRS-Part-III matched, +0.30). Stability of DPI change variability across follow-up intervals of 1-4 years was calculated on data from BeaT. Analyses used Python 3.9 (scikit-learn, scipy, pandas, numpy).

### Data Sharing Statement

Data used in the preparation of this article was obtained on 2026-06-01 from the PPMI database (www.ppmi-info.org/access-dataspecimens/download-data), RRID:SCR_006431. BeaT data are available from the corresponding author on reasonable request, subject to ethics approval. Code and model parameters are available at GitHub (https://github.com/AvivZiv/digital-proximity-index) and Zenodo (DOI:10.5281/zenodo.25008079).

## Results

The analysis cohort comprised 532 individuals: 60 HC, 202 prodromal, and 270 PD. Participants characteristics and demographics are presented in Table 1.

**Table 1.**

| **Variable** | **HC (n=60)** | **Non-NSD (n=57)** | **NSD 2a (n=62)** | **NSD 2b (n=40)** | **PD (n=270)** | **p** |
|---|---|---|---|---|---|---|
| Source split (PPMI / BeAT) | 18 / 42 | 57 / 0 | 62 / 0 | 40 / 0 | 40 / 230 |  |
| Age, yr | 61.5 [45.8, 69.3] | 66.0 [63.6, 69.8] | 68.0 [64.9, 72.4] | 67.9 [64.0, 70.7] | 66.4 [59.0, 71.0] | <0.001 |
| Female, n (%) | 34 (57%) | 42 (74%) | 24 (39%) | 16 (40%) | 100 (37%) | <0.001 |
| Education, yr | 18.0 [14.5, 18.5] (n=55) | 16.0 [14.0, 18.0] (n=56) | 16.0 [14.0, 18.0] (n=61) | 16.0 [14.0, 19.0] | 14.5 [14.5, 18.5] (n=268) | 0.011 |
| MoCA | 28.0 [25.2, 30.0] (n=54) | 27.0 [26.0, 29.0] (n=56) | 27.0 [26.0, 28.0] (n=61) | 27.0 [25.0, 28.0] | 25.0 [22.0, 27.0] (n=266) | <0.001 |
| MDS-UPDRS Total | 3.0 [0.0, 6.5] (n=55) | 11.5 [4.0, 18.0] (n=56) | 8.0 [5.0, 15.0] (n=61) | 9.0 [6.8, 14.0] | 32.0 [22.0, 43.0] (n=265) | <0.001 |
| MDS-UPDRS Part I | 4.0 [2.0, 7.0] (n=13) | 5.0 [2.0, 10.0] (n=56) | 5.0 [2.0, 9.0] (n=61) | 5.0 [4.0, 8.0] | 5.0 [3.0, 9.0] (n=38) | 0.919 |
| MDS-UPDRS Part II | 0.0 [0.0, 0.0] (n=13) | 0.0 [0.0, 3.0] (n=56) | 1.0 [0.0, 2.0] (n=61) | 0.0 [0.0, 1.2] | 5.0 [4.0, 8.0] (n=38) | <0.001 |
| MDS-UPDRS Part III | 0.0 [0.0, 1.0] (n=55) | 2.0 [0.0, 7.0] (n=56) | 2.0 [1.0, 4.0] (n=61) | 2.0 [1.0, 6.0] | 21.0 [14.0, 28.0] (n=265) | <0.001 |
| University of Pennsylvania Smell Identification Test (UPSIT) | 35.0 [31.0, 37.0] (n=13) | 30.0 [25.0, 33.0] (n=56) | 19.5 [16.0, 24.0] (n=60) | 18.0 [14.8, 24.0] | 21.0 [16.0, 28.0] (n=37) | <0.001 |
| REM sleep Behaviour Disorder Questionnaire (RBDQ) | 2.0 [1.0, 3.0] (n=55) | 3.0 [1.0, 6.0] (n=56) | 7.0 [3.0, 10.0] (n=61) | 6.0 [1.8, 11.0] | 3.0 [1.0, 5.0] (n=260) | <0.001 |
| DAT putamen SBR (bilateral mean) | 1.8 [1.8, 2.0] (n=13) | 1.7 [1.5, 2.1] (n=56) | 1.7 [1.5, 1.8] (n=52) | 1.3 [1.1, 1.5] (n=34) | 0.9 [0.7, 1.1] (n=34) | <0.001 |
| Disease duration, yr |  |  |  |  | 2.0 [1.0, 4.0] (n=268) |  |

MDS-UPDRS – Movement Disorders Society Unified Parkinson’s disease Rating Scale; DAT SBR- Dopamine Transporter Striatal Binding Ratio. Additional forty-three prodromal participants used for DPI calibration and figure 1 are given in Supplementary table S2.

### DPI Overview and spectrum

The logistic model separated HC (median DPI = 38.9) from PD (median DPI = 57.3), with prodromal spanning the intermediate range. Leave-one-participant-out cross-validation returned LOSO AUC = 0.664, balanced accuracy = 0.62 at the 0.5 probability threshold (Figure 1a and 1b). The 117 selected features comprise 36 base metrics summarized across time windows and distribution statistics, and describe seven behavioral domains (Figure 1c^30^, full list in supplementary table S1).

**Figure 1.**
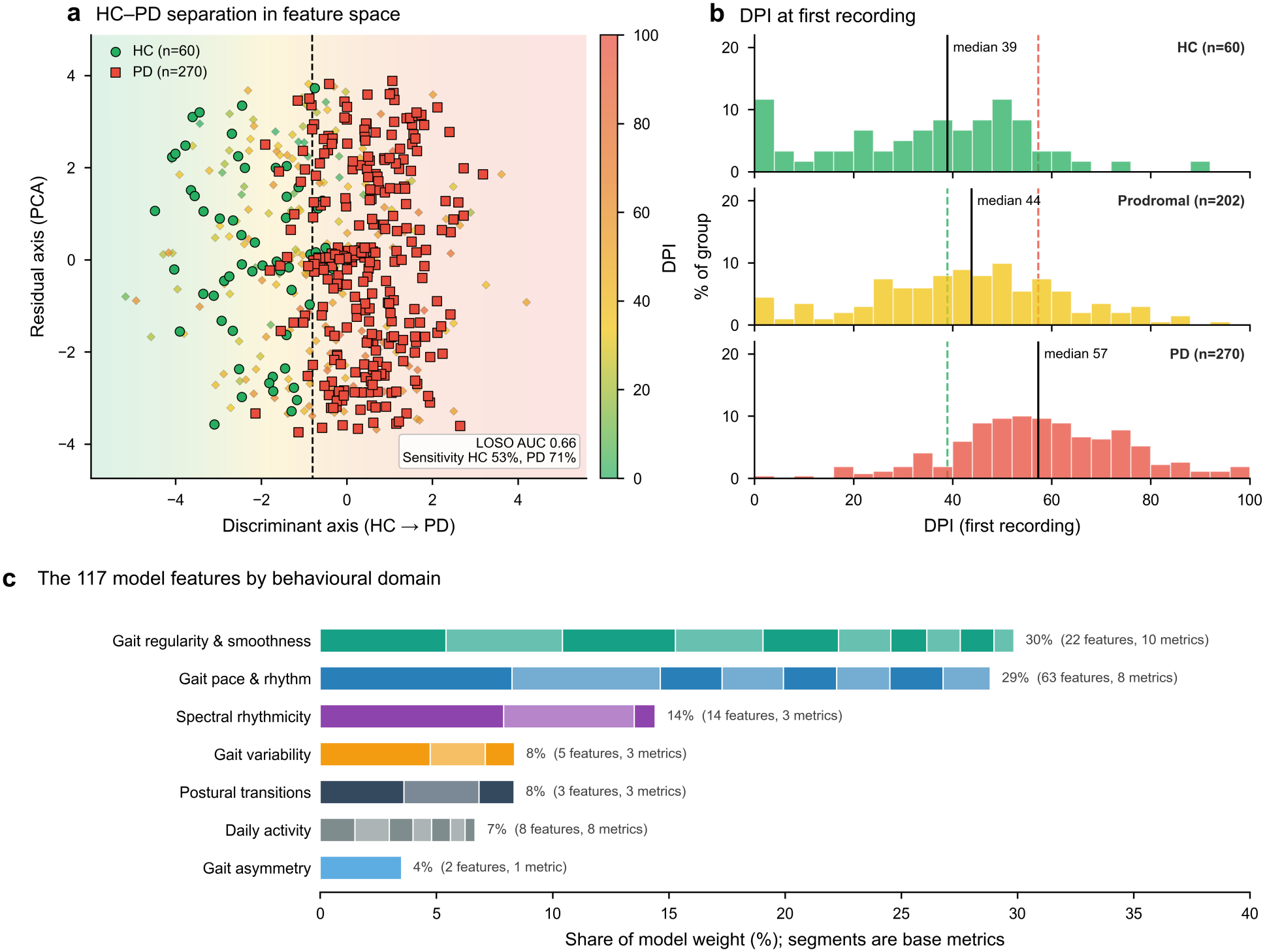
Digital Proximity Index (DPI) in healthy controls (HC), prodromal participants, and Parkinson’s disease (PD). a. Two-dimensional projection of the 117 selected features. Dashed line is the classification boundary, diamonds are prodromal participants. b. First-visit DPI scores, dashed lines are HC and PD medians. c. Features in 36 base metrics and 7 behavioral domains following established framing^30^.

Figure 2 depicts the NSD-stage group medians on the DPI spectrum. A significant difference was found among the NSD stages and HC (28.7 [14.3, 48.3]) and PD (58.4 [44.3, 69.6], p< 0.001), with a significant positive monotonic relationship (p < 0.001). Pairwise tests discriminated PD from every other stage (all p<0.05) and discriminated HC from NSD 2a (41.8 [28.8, 54.6], p=0.042) and 2b (46.0 [31.7, 54.8], p=0.018). The HC-vs-non-NSD (41.2 [23.9, 52.0]) comparison and comparisons among the prodromal stages did not reach significance (all p>0.155). Across the prodromal window, baseline DPI correlated with putaminal DaT SBR (r = −0.23, p=0.005, stage-adjusted partial r = −0.22, p=0.011), strongest within NSD 2b (r = −0.35, p=0.041). MDS-UPDRS-Part-III did not correlate (r = −0.12, p=0.15, Table S3). Among non-NSD participants, those with DaT deficiency presented with higher DPI than those with normal SBR (median 47.4 versus 38, p=0.029) (Supplementary Figure S1).

**Figure 2.**
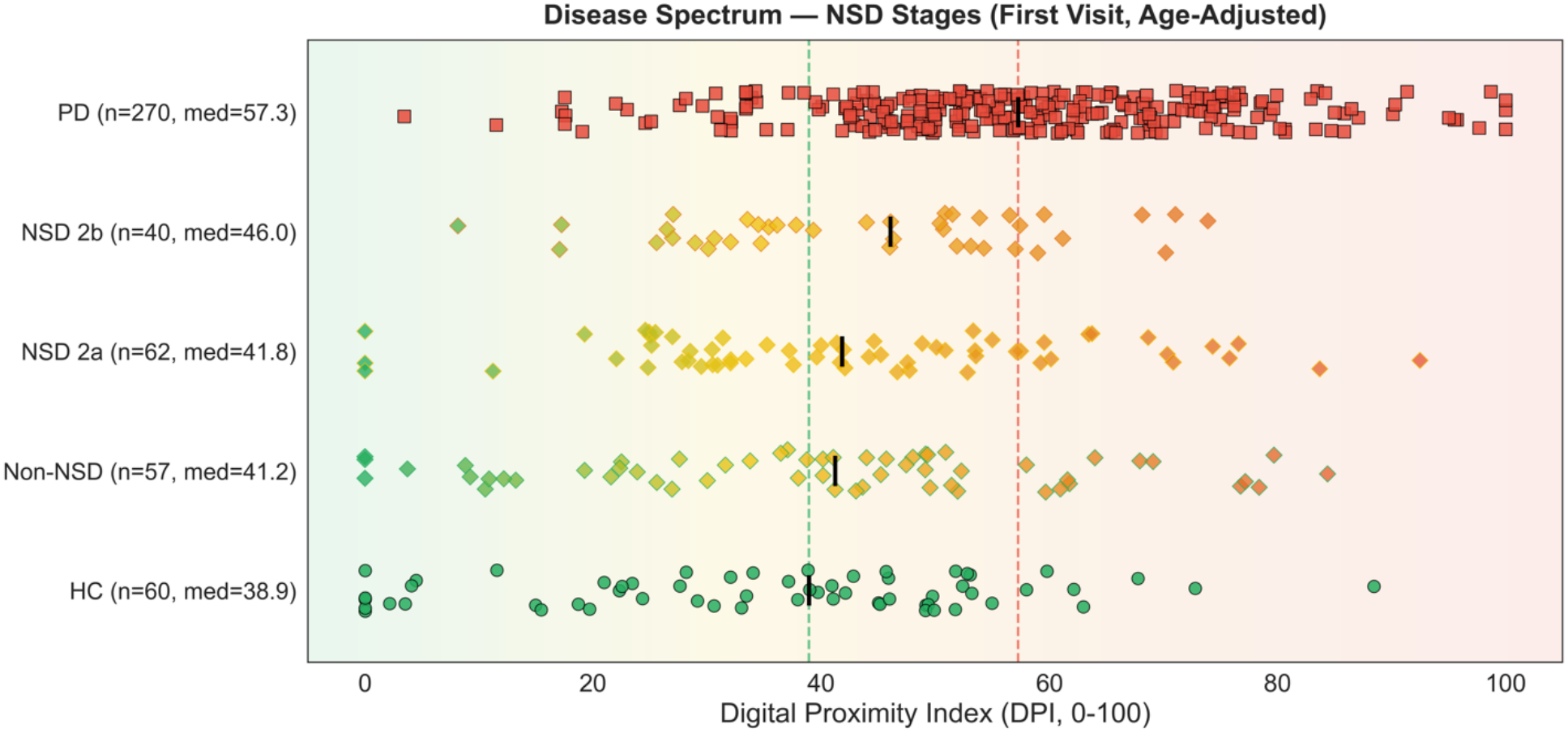
First-visit Digital Proximity Index (DPI) by group and neuronal α-synuclein disease (NSD) stage. Each marker represents one participant, with prodromal markers (diamonds) colored by DPI value. Black bars indicate group medians. Dashed lines are HC and PD median scores.

### Progression Phase Shift and NSD stage transitioners

DPI medians rose stepwise from HC through the prodromal stages to PD and were significantly elevated relative to HC from NSD 2a onwards (all p < 0.05). MDS-UPDRS-III remained at HC levels across the prodromal phase (2-3 points versus 2 in HC, all p > 0.07) and rose sharply only at diagnosed PD. After stage normalization, DPI moved significantly further from HC than MDS-UPDRS-III in all three prodromal groups (Non-NSD, NSD 2a and NSD 2b; all p < 0.001; Figure 3a).

**Figure 3.**
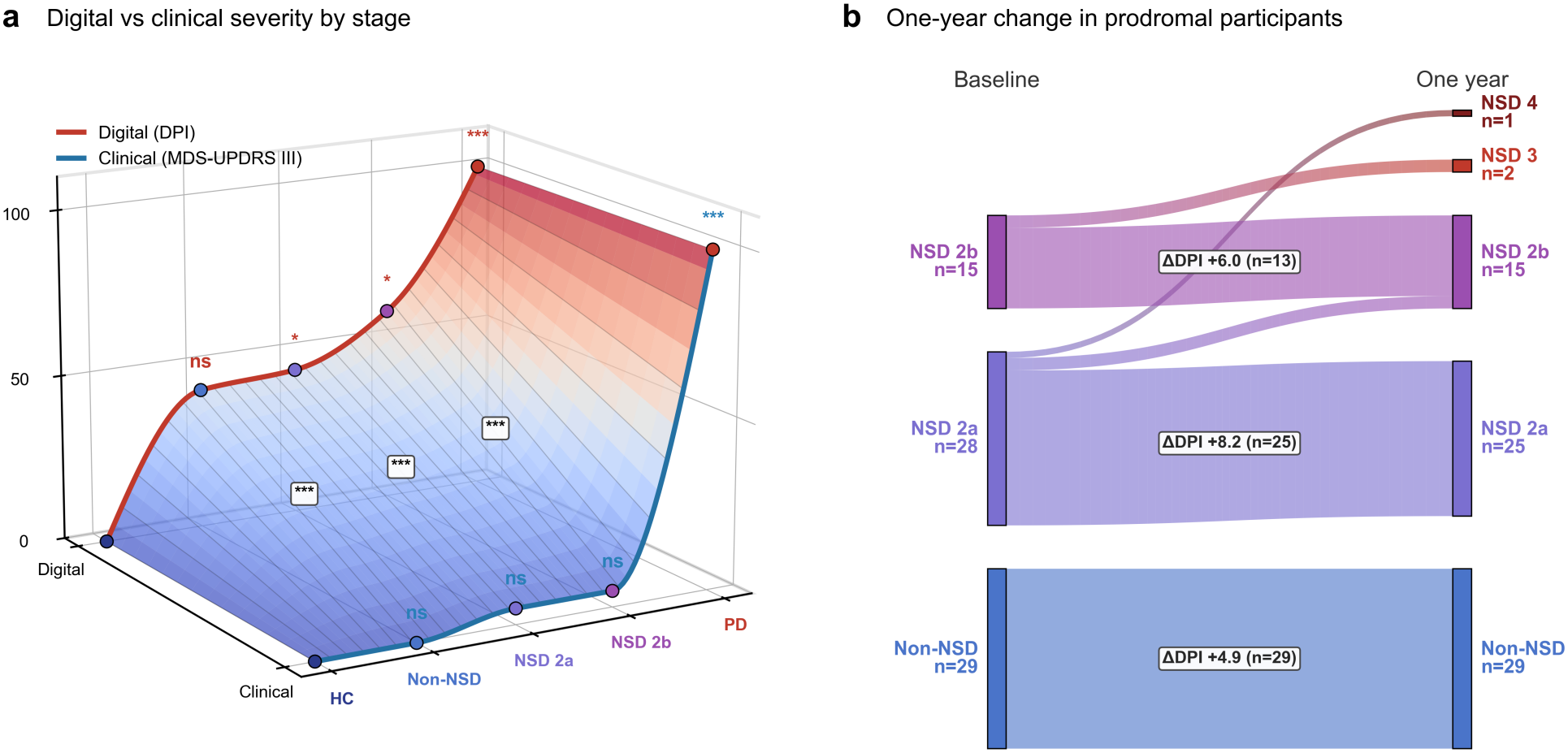
a. Stage-normalized DPI (red) and MDS-UPDRS Part III (blue) severity (HC = 0, PD = 100). Colored asterisks are comparison versus HC; boxed asterisks are DPI versus MDS-UPDRS. b. One-year NSD stage transitions in 72 prodromal participants; labels are mean ΔDPI.

Of 159 prodromal participants with a baseline recording at Non-NSD, NSD 2a or NSD 2b, 72 had a usable one-year follow-up; baseline DPI did not differ significantly between those with and without follow-up. Over a median follow-up of one-year, DPI increased in the prodromal participants by a mean of +6.1 points (95% CI +2.1 to +10.0), with 47 of 72 (65%) worsening. Only 5 of 72 participants (6.9%) advanced an NSD stage: 3/28 (10.7%) from 2a and 2/15 (13.3%) from 2b. DPI increased by +7.4 points across all three. DPI also increased in the 67 participants whose stage did not change (mean +6.3 95% CI 2.1-10.5, p= 0.004), with positive point estimates in every group: Non-NSD +4.9 (95%CI −2.5 to +12.2), NSD 2a +8.2 (1.8-14.5), and NSD 2b +6.0 (−4.4 to +16.3) (Figure 3b). Healthy controls showed no drift (-0.9 points/year 95% CI -5.2 to +3.3).

### Sample Size Analysis

The mean one-year DPI change was +7.5 in NSD 2a+2b. To detect a 30% slowing of progression (80% power, one-sided α = 0.10), DPI required approximately one-third of the per-arm sample needed using MDS-UPDRS-III alone. Adding DaT scan putaminal SBR as a disjunctive co-primary reduced this by a further ∼43%, and ∼80% relative to MDS-UPDRS-III alone, making DPI + DaT the most efficient design (Figure 4a, Table S4). The same ordering holds on a two-year design, with ≈ 93/arm versus ≈ 512/arm for DPI versus MDS-UPDRS-III alone, and ≈ 60/arm versus ≈ 169/arm with DaT added. At the sample size giving MDS-UPDRS-III + DaT 80% power, DPI + DaT achieves 98% power, DPI alone 94%, while MDS-UPDRS-III alone reached only 48% power (Figure 4b).

**Figure 4.**
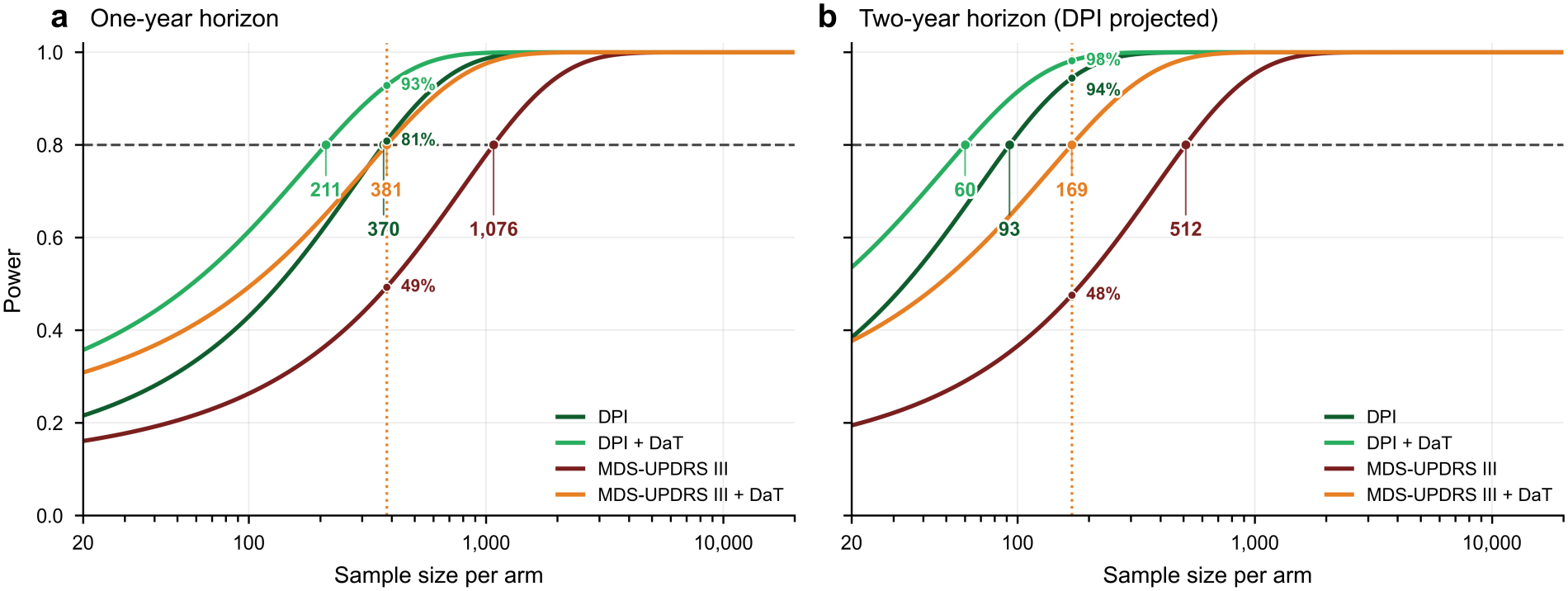
Power versus per-arm sample size to detect 30% slowing of progression in NSD 2a/2b participants, for four endpoints. a. One-year trial, observed change. b. Two-year trial, DPI change is projected from the one-year rate. Horizontal line is 80% power.

Across the two-year sensitivity grid, DPI alone required fewer participants than MDS-UPDRS-III alone under every SD assumption, and DPI + DaT required fewer than MDS-UPDRS-III + DaT in all combinations except the most extreme (SD doubling with ρ= +0.50 (Supplementary Figure S2). The SD assumption was tested in the BeaT prodromal cohort (not NSD staged) with up to 4 years of follow-up, using the same endpoint definition. SD change was similar to PPMI at one year (SD ratio 1.21, 95% CI 0.86–1.75), with no evidence of dependence on follow-up interval (Brown–Forsythe p = 0.94; Table S5).

## Discussion

The study demonstrated that one week annually, passively collected digital mobility measures can distinguish biologically defined prodromal stages of synucleinopathy, and track disease progression within individuals over time. Importantly, our findings demonstrate that the Digital Proximity Index (DPI), a machine-learned composite of passively recorded gait features, captures cross-sectional and longitudinal motor change in a biologically staged prodromal cohort with greater sensitivity than the MDS-UPDRS-III, translating into substantially reduced sample size requirements for clinical trials.

Previous wearable studies have shown that digital health technologies (DHT) are able to identify subtle motor changes in populations at risk, such as non-manifesting LRRK2 carriers^20^ and in isolated RBD, occur before phenoconversion^21^. Gait features also predicted clinical PD in a prospective risk cohort^31^, and wrist accelerometry showed deviation of activity features in prodromal cases years before PD clinical symptoms^22^. Longitudinal wearable data in recently diagnosed clinical disease^16,17,24,29^ and iRBD^23,32^ suggest that such technologies are more sensitive than clinical scales^32^ and can detect progression. To our knowledge, no study has yet positioned a continuous digital outcome against biological staging or evaluated one as a longitudinal endpoint in a biologically defined prodromal population. Our findings show that the DPI distinguished biologically defined prodromal stages where the established clinical scale could not. DPI significantly differed from HC already at NSD 2a, whereas MDS-UPDRS-III showed no significant difference from HC across any prodromal stage, consistent with a well-documented floor effect in minimally symptomatic PD or iRBD cohorts^33^. This early divergence indicates that passive digital monitoring captures motor deterioration before it is clinically apparent.

The validity of DPI is supported by its correlation with dopaminergic deficit. At baseline, higher DPI was modestly associated with lower putaminal DaT binding across the prodromal cohort and indeed, the association was strongest within NSD 2b, the stage in which nigrostriatal loss is established. However, the association was held even after adjustment for NSD stage, suggesting that it doesn’t merely reflect the definition of the stages. Non-NSD participants with DaT deficit had a +9.4-points higher DPI than those with normal DaT, further strengthening the connection and indicating that the mobility changes are linked to the degree of nigrostriatal degeneration and specific to disease pathology.

Longitudinally, DPI captured progression that was not observed by the categorical NSD staging. Over a median follow-up of one year, only a small number of prodromal participants advanced an NSD-ISS stage consistent with the slow rate of categorical change expected in prodromal cohorts. By contrast, DPI rose across the prodromal cohort, including those participants whose NSD stage was unchanged, while HC showed no drift. This continuous sensitivity to within-person change, independent of categorical stage transition, suggests that the information in DPI could be more granular, allowing for higher sensitivity to change which will be essentially vital for any novel endpoint.

The high sensitivity of DPI to prodromal progression translates directly into trial efficiency and smaller required sample sizes. As an endpoint in a two-year trial, DPI required approximately one-fifth of the per-arm sample needed with the clinical rating scale. But even pairing the clinical outcome with putaminal DaT SBR as a disjunctive co-primary yielded a higher sample size than that needed when using the digital measure. Similar findings were recently reported in iRBD^23^ underscoring the potential of such measures to enable substantially more efficient early phase prodromal disease modifying clinical trials, increasing probability to detect change while ensuring cost effective trials.

The design as a composite score confers specific advantages over single-measure endpoints. Wearable sensors generate large volumes of data across hours or days, but individual gait metrics are noisy and highly correlated, relying on a single measure risk both low power and instability. By contrast, composite scores pool information across features so that noise averages out and progression is estimated more reliably than from any single measure. The DPI was constructed from 117 features spanning seven gait domains, with the pace and rhythm domains contributing most. These domains are among the earliest and most consistently affected in prodromal and early PD^34,35^ reflecting their importance and specificity to PD. Further, the multi-domain aggregation is consistent with evidence that composite digital endpoints outperform their individual components. For example, a smartphone bradykinesia composite worsened over one year in iRBD^23^ and a machine-learned wrist-movement composite tracked prodromal progression more sensitively than clinical measures^36^. Perhaps most convincing is in the PASADENA trial, where the primary endpoint of MDS-UPDRS-III did not show significant change between active treatment and placebo groups while the exploratory digital composite measure presented a potential therapeutic signal^37^. A key advantage of the DPI’s data-driven construction is that it weights features by their discriminative contribution to the reference group (HC and PD), ensuring that the signal most relevant to disease burden is amplified. The trade-off is interpretability by which the score may be explainable but has no physical unit, and its individual components cannot be read in isolation. Nonetheless, the capacity to detect subtle, multi-domain motor change in a minimally symptomatic prodromal population with the sample-size gains that follow, represents the fundamental value of a composite digital endpoint for disease modifying early phase trial design.

This study has several limitations. The healthy cohort was younger than the prodromal and PD cohorts. Age adjustment and the exclusion of features with a cross-cohort offset reduce risk but cannot remove it. The central prodromal findings were less exposed, because both the ordering across NSD stages and the longitudinal change are comparisons within the prodromal group. Additionally, follow-up was a median of one year. The two-year behavior was projected rather than observed, and some estimates rest on small numbers (i.e., stage transitions and controls with repeat recordings). PPMI’s prodromal arm is recruited through specific risk routes (hyposmia, RBD and genetic status) and DPI may behave differently in people identified by population screening or by seed amplification alone. Lastly, DPI was derived from a single sensor worn on the lower back using validated algorithms^18,28^. Wrist-worn sensors are more acceptable over long recordings and are widely used^17,22^ but they estimate mobility less directly although they may capture other signals. We therefore plan to apply the same derivation to wrist recordings using the same study design.

The developed DPI demonstrates that passively recorded mobility measures, summarized as a single composite score, can be highly useful in the prodromal landscape at which clinical assessment is largely blind. Composite digital endpoints of this kind reframe what is measurable in the prodromal window rather than waiting for clinical threshold crossings that arrive late and discretely, they capture the biological gradient continuously, and in everyday life. Validation in an independent prodromal cohort and extension to wrist-worn sensors are needed as next steps to further develop such solutions for regulatory acceptance in clinical trials.

## Data Availability

Data used in the preparation of this article was obtained on 2026-06-01 from the PPMI database (www.ppmi-info.org/access-dataspecimens/download-data), RRID:SCR_006431. BeaT data are available from the corresponding author on reasonable request, subject to ethics approval.

## Acknowledgment

We thank the PPMI and BeaT participants and their families and study staff for all their help with these projects.

## Authors’ Roles

1. Research project:
  A. Conception – A.Z.; A.T.; A.M.
  B. Organization – A.Z.; N.L.; R.V.G.; G.R.; T.S.; A.M.
  C. Execution – A.Z.
2. Statistical Analysis:
  A. Design – A.Z.; A.M.
  B. Execution – A.Z.
  C. Review and Critique – A.Z.; N.L.; R.V.G.; G.R.; A.T.; M.C.B; C.S.C; D.-E.L; T.S.; A.M
3. Manuscript Preparation:
  A. Writing of the first draft – A.Z.; A.M.
  B. Review and Critique - N.L.; R.V.G.; G.R.; A.T.; R.N.A.; M.C.B.; C.S.C.; D.-E.L.; A.S.; R.K.; E.R.; U.V.; E.F.; M.F.; C.K.; Y.X.; T.S.; K.M.; A.M

## References

1. Berg D, Postuma RB, Adler CH, et al. MDS research criteria for prodromal Parkinson’s disease. Mov Disord Off J Mov Disord Soc 2015;30(12):1600–1611. 10.1002/mds.26431

2. Kalia LV, Lang AE. Parkinson’s disease. Lancet 2015;386(9996):896–912. 10.1016/S0140-6736(14)61393-3

3. Braak H, Del Tredici K, Rüb U, et al. Staging of brain pathology related to sporadic Parkinson’s disease. Neurobiol Aging 2003;24(2):197–211. 10.1016/s0197-4580(02)00065-9

4. Gaenslen A, Swid I, Liepelt-Scarfone I, Godau J, Berg D. The patients’ perception of prodromal symptoms before the initial diagnosis of Parkinson’s disease. Mov Disord Off J Mov Disord Soc 2011;26(4):653–658. 10.1002/mds.23499

5. Goetz CG, Tilley BC, Shaftman SR, et al. Movement Disorder Society-sponsored revision of the Unified Parkinson’s Disease Rating Scale (MDS-UPDRS): scale presentation and clinimetric testing results. Mov Disord Off J Mov Disord Soc 2008;23(15):2129–2170. 10.1002/mds.22340

6. Heinzel S, Berg D, Gasser T, et al. Update of the MDS research criteria for prodromal Parkinson’s disease. Mov Disord Off J Mov Disord Soc 2019;34(10):1464–1470. 10.1002/mds.27802

7. Jennings D, Siderowf A, Stern M, et al. Conversion to Parkinson Disease in the PARS Hyposmic and Dopamine Transporter-Deficit Prodromal Cohort. JAMA Neurol 2017;74(8):933–940. 10.1001/jamaneurol.2017.0985

8. de Klerk GW, van Laar T, Meles SK. A retrospective study of the MDS criteria for prodromal Parkinson’s disease in the general population. NPJ Park Dis 2024;10(1):125. 10.1038/s41531-024-00739-6

9. Siderowf A, Concha-Marambio L, Lafontant D-E, et al. Assessment of heterogeneity among participants in the Parkinson’s Progression Markers Initiative cohort using α-synuclein seed amplification: a cross-sectional study. Lancet Neurol 2023;22(5):407–417. 10.1016/S1474-4422(23)00109-6

10. Simuni T, Chahine LM, Poston K, et al. A biological definition of neuronal α-synuclein disease: towards an integrated staging system for research. Lancet Neurol 2024;23(2):178–190. 10.1016/S1474-4422(23)00405-2

11. Dam T, Pagano G, Brumm MC, et al. Neuronal alpha-Synuclein Disease integrated staging system performance in PPMI, PASADENA, and SPARK baseline cohorts. NPJ Park Dis 2024;10(1):178. 10.1038/s41531-024-00789-w

12. Parkinson’s Progression Markers Initiative. PPMI Groups and Subgroups Guidance Document for Statistical Analysis.

13. Simuni T, Gochanour C, Nair AR, et al. Neuronal α-Synuclein Disease Stage Progression over 5 Years. Mov Disord Off J Mov Disord Soc 2025;40(7):1318–1330. 10.1002/mds.30191

14. Morgan C, Rolinski M, McNaney R, et al. Systematic Review Looking at the Use of Technology to Measure Free-Living Symptom and Activity Outcomes in Parkinson’s Disease in the Home or a Home-like Environment. J Park Dis 2020;10(2):429–454. 10.3233/JPD-191781

15. Mirelman A, Rochester L, Simuni T, Hausdoff JM. Digital mobility measures to predict Parkinson’s disease. Lancet Neurol 2023;22(12):1098–1100. 10.1016/S1474-4422(23)00376-9

16. Sotirakis C, Su Z, Brzezicki MA, et al. Identification of motor progression in Parkinson’s disease using wearable sensors and machine learning. NPJ Park Dis 2023;9(1):142. 10.1038/s41531-023-00581-2

17. Adams JL, Kangarloo T, Tracey B, et al. Using a smartwatch and smartphone to assess early Parkinson’s disease in the WATCH-PD study. NPJ Park Dis 2023;9(1):64. 10.1038/s41531-023-00497-x

18. Micó-Amigo ME, Bonci T, Paraschiv-Ionescu A, et al. Assessing real-world gait with digital technology? Validation, insights and recommendations from the Mobilise-D consortium. J Neuroengineering Rehabil 2023;20(1):78. 10.1186/s12984-023-01198-5

19. Rochester L, Mazzà C, Mueller A, et al. A Roadmap to Inform Development, Validation and Approval of Digital Mobility Outcomes: The Mobilise-D Approach. Digit Biomark 2020;4(Suppl 1):13–27. 10.1159/000512513

20. Mirelman A, Gurevich T, Giladi N, et al. Gait alterations in healthy carriers of the LRRK2 G2019S mutation. Ann Neurol 2011;69(1):193–197. 10.1002/ana.22165

21. Cen S, Zhang H, Li Y, et al. Gait Analysis with Wearable Sensors in Isolated REM Sleep Behavior Disorder Associated with Phenoconversion: An Explorative Study. J Park Dis 2024;14(5):1027–1037. 10.3233/JPD-230397

22. Schalkamp A-K, Peall KJ, Harrison NA, Sandor C. Wearable movement-tracking data identify Parkinson’s disease years before clinical diagnosis. Nat Med 2023;29(8):2048–2056. 10.1038/s41591-023-02440-2

23. Bouhadoun S, Taylor KI, Lambrecht S, et al. Smartphone-derived digital motor measures to monitor progression in idiopathic REM sleep behavior disorder. Npj Park Dis 2026;12(1):252. 10.1038/s41531-026-01440-6

24. Lipsmeier F, Taylor KI, Postuma RB, et al. Reliability and validity of the Roche PD Mobile Application for remote monitoring of early Parkinson’s disease. Sci Rep 2022;12(1):12081. 10.1038/s41598-022-15874-4

25. Marek K, Chowdhury S, Siderowf A, et al. The Parkinson’s progression markers initiative (PPMI) - establishing a PD biomarker cohort. Ann Clin Transl Neurol 2018;5(12):1460–1477. 10.1002/acn3.644

26. Mirelman A, Ben Or Frank M, Melamed M, et al. Detecting Sensitive Mobility Features for Parkinson’s Disease Stages Via Machine Learning. Mov Disord Off J Mov Disord Soc 2021;36(9):2144–2155. 10.1002/mds.28631

27. Thaler A, Livne V, Rubinstein E, et al. Mild cognitive impairment among LRRK2 and GBA1 patients with Parkinson’s disease. Parkinsonism Relat Disord 2024;123:106970. 10.1016/j.parkreldis.2024.106970

28. Palmerini L, Reggi L, Bonci T, et al. Mobility recorded by wearable devices and gold standards: the Mobilise-D procedure for data standardization. Sci Data 2023;10(1):38. 10.1038/s41597-023-01930-9

29. Mirelman A, Volkov J, Salomon A, et al. Digital Mobility Measures: A Window into Real-World Severity and Progression of Parkinson’s Disease. Mov Disord Off J Mov Disord Soc 2024;39(2):328–338. 10.1002/mds.29689

30. Lord S, Galna B, Verghese J, et al. Independent domains of gait in older adults and associated motor and nonmotor attributes: validation of a factor analysis approach. J Gerontol A Biol Sci Med Sci 2013;68(7):820–827. 10.1093/gerona/gls255

31. Del Din S, Elshehabi M, Galna B, et al. Gait analysis with wearables predicts conversion to parkinson disease. Ann Neurol 2019;86(3):357–367. 10.1002/ana.25548

32. Elasfar S, Hameed H, Ehgoetz Martens K. Motor features that distinguish isolated REM sleep behavior disorder patients from healthy controls: A systematic review. J Park Dis 2025;15(7):1155–1193. 10.1177/1877718X251359225

33. Regnault A, Boroojerdi B, Meunier J, et al. Does the MDS-UPDRS provide the precision to assess progression in early Parkinson’s disease? Learnings from the Parkinson’s progression marker initiative cohort. J Neurol 2019;266(8):1927–1936. 10.1007/s00415-019-09348-3

34. Del Din S, Kirk C, Yarnall AJ, Rochester L, Hausdorff JM. Body-Worn Sensors for Remote Monitoring of Parkinson’s Disease Motor Symptoms: Vision, State of the Art, and Challenges Ahead. J Park Dis 2021;11(s1):S35–S47. 10.3233/JPD-202471

35. Mirelman A, Bonato P, Camicioli R, et al. Gait impairments in Parkinson’s disease. Lancet Neurol 2019;18(7):697–708. 10.1016/S1474-4422(19)30044-4

36. Gupta AS, Patel S. Wrist accelerometry and machine learning sensitively capture disease progression in prodromal Parkinson’s disease. NPJ Park Dis 2025;11(1):171. 10.1038/s41531-025-01034-8

37. Pagano G, Taylor KI, Anzures-Cabrera J, et al. Trial of Prasinezumab in Early-Stage Parkinson’s Disease. N Engl J Med 2022;387(5):421–432. 10.1056/NEJMoa2202867

