## Supplemental Material for "Digital Mobility Measures Detect Progression in Prodromal Parkinson’s: Implications for Clinical Trials"

**Supplementary Material**

**Supplementary Methods S1. DPI model specification**.

The model is fully defined by the following locked parameters, estimated once and applied unchanged to every recording. Follow-up recordings made at least 0.5 years after the first whose recorded age was missing or identical to the first-recording age were assigned the first-recording age plus the elapsed time, and any remaining missing age was set to 66.0 years. The linear effect of age is removed per feature (coefficients estimated on the reference cohort of 60 HC and 270 PD), and each feature is mapped to [0, 1] with a quantile transformer (uniform output, 330 quantiles).

Each candidate is scored for discrimination by the one-way ANOVA F-statistic for HC versus early PD on quantile-transformed values, and for reliability by ICC(2,1) (two-way random effects, absolute agreement, single measure) between the first two recordings of the 25 HC with repeat recordings (21 BeaT, 4 PPMI) on age-adjusted values. Features without an ICC estimate (fewer than 8 complete pairs) receive the median ICC. Both scores are min–max scaled to [0.01, 1] and combined as S = F^(1−λ)·ICC^λ with λ = 0.944, and the 117 features with the highest S are retained.

The classifier is an L2-penalised logistic regression (C = 0.005, L-BFGS solver, at most 10,000 iterations, balanced class weights of 1.92 for HC and 0.68 for early PD, random state 42, intercept 0.0697) trained on 60 HC and 170 early PD. The raw score is the logit s = wᵀx + b. It is anchored as u = 100·(s − a_HC)/(a_PD − a_HC) with a_HC = −0.0395 and a_PD = 0.0579, the training-set class medians of s. The rescaling limits u_min = −219.9 and u_max = 339.1 are the minimum and maximum of first-recording u across all participants (HC, prodromal and PD) after excluding values outside [Q₁ − 1.5·IQR, Q₃ + 1.5·IQR]. The final score is DPI = clip(100·(u − u_min)/(u_max − u_min), 0, 100) = clip(46.60 + 183.63·s, 0, 100).

λ, K and C were selected by differential evolution (λ ∈ [0.6, 1], K ∈ [90, 180], C ∈ [0.005, 0.2]; population 12, 20 generations, seed 3) to minimize the one-year sample size in the 32 Non-NSD one-year pairs, participant to median DPI ordered HC < Non-NSD < PD. C was then refined on a local Non-NSD grid to 0.005. To score a new recording, its features are imputed, age-adjusted and quantile-transformed with the stored reference parameters, the 117 selected features are extracted, and the closed form above is applied. No parameter is re-estimated at scoring. Analyses were run in Python 3.9.6 with scikit-learn 1.5.2, NumPy 2.0.2, SciPy 1.13.1 and pandas 2.2.3. All fitted parameters are provided in machine-readable form in GitHub and Zenodo as described in the data sharing section.

The 117-dimensional feature space was visualized in a 2D plane split into a disease-discriminant axis presenting a normalized Linear Discriminant Analysis (LDA) score, sign-flipped so HC present on the left, while the residual axis displayed the first principal component (PCA) of the LDA-isolated residuals. A decision boundary from a logistic regression model fit on these two coordinates was computed, with the background gradient indicating classification probability. Extreme outliers were cropped from the display using a Tukey 2.5*IQR fence.

**Supplementary Table S1. Full 117 feature list with coefficients** For each feature: behavioural domain, base mobility metric, sensor axis (AP, antero-posterior; ML, medio-lateral; V, vertical), walking-bout window, summary statistic, logistic-regression coefficient, share of the model's total absolute coefficient weight, and test–retest reliability (ICC(2,1)) in healthy controls. Features enter the model age-adjusted and quantile-transformed to [0, 1], so coefficients are on a common scale. A positive coefficient indicates that higher values are more PD-like.

| **Domain** | **Base metric** | **Axis** | **Window** | **Statistic** | **Feature** | **Coefficient** | **Share of model weight (%)** | **ICC(2,1)** |
| --- | --- | --- | --- | --- | --- | --- | --- | --- |
| Gait regularity & smoothness | step regularity, antero-posterior | AP | 60sec | Prc10 | stpRegAP_60sec_Prc10 | -0.0299 | 2.11 | 0.74 |
| Gait regularity & smoothness | step regularity, medio-lateral | ML | 10sec | Prc10 | stpRegML_10sec_Prc10 | 0.0278 | 1.97 | 0.79 |
| Gait regularity & smoothness | step regularity, antero-posterior | AP | 60sec | mean | stpRegAP_60sec | -0.0262 | 1.85 | 0.73 |
| Gait regularity & smoothness | step regularity, medio-lateral | ML | 30sec | Prc10 | stpRegML_30sec_Prc10 | 0.0256 | 1.81 | 0.73 |
| Gait regularity & smoothness | step regularity, vertical | V | 30sec | mean | stpRegV_30sec | -0.0246 | 1.74 | 0.76 |
| Gait regularity & smoothness | step regularity, vertical | V | 30sec | Prc90 | stpRegV_30sec_Prc90 | -0.0225 | 1.59 | 0.78 |
| Gait regularity & smoothness | trunk acceleration range, vertical | V | 10sec | STD | rngV_10sec_STD | 0.0219 | 1.55 | 0.77 |
| Gait regularity & smoothness | stride regularity, medio-lateral | ML | 10sec | Prc90 | strRegML_10sec_Prc90 | 0.0217 | 1.54 | 0.86 |
| Gait regularity & smoothness | step regularity, vertical | V | 10sec | Prc90 | stpRegV_10sec_Prc90 | -0.0217 | 1.53 | 0.81 |
| Gait regularity & smoothness | step regularity, antero-posterior | AP | 60sec | Prc90 | stpRegAP_60sec_Prc90 | -0.0205 | 1.45 | 0.78 |
| Gait regularity & smoothness | sample entropy, antero-posterior | AP | 30sec | Prc10 | SampEntropyAP_30sec_Prc10 | -0.0204 | 1.44 | 0.76 |
| Gait regularity & smoothness | movement smoothness (SPARC), medio-lateral | ML | 10sec | mean | SparcML_10sec | -0.0194 | 1.37 | 0.82 |
| Gait regularity & smoothness | trunk acceleration RMS, medio-lateral (sway) | ML | 10sec | Kurtosis | rmsML_10sec_Kurtosis | -0.0192 | 1.36 | 0.87 |
| Gait regularity & smoothness | stride regularity, medio-lateral | ML | 10sec | mean | strRegML_10sec | 0.0185 | 1.31 | 0.81 |
| Gait regularity & smoothness | movement smoothness (SPARC), medio-lateral | ML | 10sec | Prc10 | SparcML_10sec_Prc10 | -0.0179 | 1.27 | 0.87 |
| Gait regularity & smoothness | harmonic ratio, antero-posterior | AP | 30sec | mean | HRap_30sec | -0.0177 | 1.26 | 0.77 |
| Gait regularity & smoothness | stride regularity, medio-lateral | ML | 10sec | STD | strRegML_10sec_STD | 0.0160 | 1.14 | 0.80 |
| Gait regularity & smoothness | stride regularity, medio-lateral | ML | 10sec | Prc10 | strRegML_10sec_Prc10 | 0.0145 | 1.03 | 0.89 |
| Gait regularity & smoothness | harmonic ratio, antero-posterior | AP | 60sec | mean | HRap_60sec | -0.0140 | 0.99 | 0.79 |
| Gait regularity & smoothness | movement smoothness (SPARC), vertical | V | 30sec | Prc90 | SparcV_30sec_Prc90 | 0.0122 | 0.87 | 0.85 |
| Gait regularity & smoothness | movement smoothness (SPARC), medio-lateral | ML | 30sec | mean | SparcML_30sec | -0.0085 | 0.60 | 0.83 |
| Gait regularity & smoothness | trunk acceleration RMS, medio-lateral (sway) | ML | 10sec | Skewness | rmsML_10sec_Skewness | -0.0012 | 0.09 | 0.85 |
| Gait pace & rhythm | step length |  | 10sec | STD | StepLength_10sec_STD | 0.0265 | 1.87 | 0.85 |
| Gait pace & rhythm | dominant frequency, medio-lateral | ML | 10sec | STD | frqML_10sec_STD | -0.0241 | 1.70 | 0.79 |
| Gait pace & rhythm | dominant frequency, medio-lateral | ML | 10sec | Prc10 | frqML_10sec_Prc10 | 0.0200 | 1.42 | 0.84 |
| Gait pace & rhythm | step length |  | 30sec | STD | StepLength_30sec_STD | 0.0200 | 1.41 | 0.89 |
| Gait pace & rhythm | dominant frequency, medio-lateral | ML | 60sec | STD | frqML_60sec_STD | -0.0177 | 1.25 | 0.80 |
| Gait pace & rhythm | step length |  | 10sec | Kurtosis | StepLength_10sec_Kurtosis | -0.0171 | 1.21 | 0.97 |
| Gait pace & rhythm | step length |  | 10sec | Prc90 | StepLength_10sec_Prc90 | 0.0129 | 0.91 | 0.90 |
| Gait pace & rhythm | step length |  | 30sec | Prc90 | StepLength_30sec_Prc90 | 0.0126 | 0.89 | 0.88 |
| Gait pace & rhythm | step length |  | 60sec | Prc90 | StepLength_60sec_Prc90 | 0.0120 | 0.85 | 0.86 |
| Gait pace & rhythm | cadence (time-based) |  | 60sec | Prc10 | CadenceTime_60sec_Prc10 | -0.0113 | 0.80 | 0.84 |
| Gait pace & rhythm | cadence (frequency-based) |  | 30sec | Prc10 | CadenceFreqency_30sec_Prc10 | -0.0111 | 0.79 | 0.84 |
| Gait pace & rhythm | dominant frequency, vertical | V | 30sec | Prc10 | frqV_30sec_Prc10 | -0.0111 | 0.79 | 0.84 |
| Gait pace & rhythm | cadence (time-based) |  | 30sec | Prc10 | CadenceTime_30sec_Prc10 | -0.0108 | 0.77 | 0.85 |
| Gait pace & rhythm | stride duration |  | 60sec | Prc90 | StrideTime_60sec_Prc90 | 0.0100 | 0.70 | 0.84 |
| Gait pace & rhythm | dominant frequency, antero-posterior | AP | 30sec | Prc10 | frqAP_30sec_Prc10 | -0.0099 | 0.70 | 0.81 |
| Gait pace & rhythm | step duration |  | 60sec | Prc90 | StepTime_60sec_Prc90 | 0.0098 | 0.69 | 0.83 |
| Gait pace & rhythm | step duration |  | 30sec | Prc90 | StepTime_30sec_Prc90 | 0.0080 | 0.56 | 0.82 |
| Gait pace & rhythm | step length |  | 60sec | STD | StepLength_60sec_STD | 0.0079 | 0.56 | 0.83 |
| Gait pace & rhythm | stride duration |  | 30sec | Prc90 | StrideTime_30sec_Prc90 | 0.0079 | 0.56 | 0.82 |
| Gait pace & rhythm | step length |  | 10sec | Skewness | StepLength_10sec_Skewness | 0.0077 | 0.54 | 0.82 |
| Gait pace & rhythm | stride duration |  | 60sec | Prc10 | StrideTime_60sec_Prc10 | 0.0075 | 0.53 | 0.88 |
| Gait pace & rhythm | step duration |  | 60sec | Prc10 | StepTime_60sec_Prc10 | 0.0071 | 0.50 | 0.88 |
| Gait pace & rhythm | dominant frequency, medio-lateral | ML | 10sec | Prc90 | frqML_10sec_Prc90 | 0.0071 | 0.50 | 0.84 |
| Gait pace & rhythm | dominant frequency, medio-lateral | ML | 30sec | Prc10 | frqML_30sec_Prc10 | 0.0070 | 0.50 | 0.82 |
| Gait pace & rhythm | cadence (frequency-based) |  | 60sec | Prc10 | CadenceFreqency_60sec_Prc10 | -0.0063 | 0.44 | 0.85 |
| Gait pace & rhythm | dominant frequency, vertical | V | 60sec | Prc10 | frqV_60sec_Prc10 | -0.0063 | 0.44 | 0.85 |
| Gait pace & rhythm | dominant frequency, medio-lateral | ML | 30sec | mean | frqML_30sec | 0.0056 | 0.40 | 0.87 |
| Gait pace & rhythm | stride duration |  | 30sec | mean | StrideTime_30sec | 0.0054 | 0.38 | 0.91 |
| Gait pace & rhythm | dominant frequency, vertical | V | 30sec | mean | frqV_30sec | -0.0054 | 0.38 | 0.90 |
| Gait pace & rhythm | cadence (frequency-based) |  | 30sec | mean | CadenceFreqency_30sec | -0.0054 | 0.38 | 0.90 |
| Gait pace & rhythm | dominant frequency, antero-posterior | AP | 60sec | Prc90 | frqAP_60sec_Prc90 | -0.0053 | 0.37 | 0.93 |
| Gait pace & rhythm | dominant frequency, antero-posterior | AP | 30sec | mean | frqAP_30sec | -0.0050 | 0.36 | 0.92 |
| Gait pace & rhythm | step duration |  | 30sec | mean | StepTime_30sec | 0.0050 | 0.35 | 0.91 |
| Gait pace & rhythm | step duration |  | 30sec | Prc10 | StepTime_30sec_Prc10 | 0.0049 | 0.34 | 0.87 |
| Gait pace & rhythm | stride duration |  | 30sec | Prc10 | StrideTime_30sec_Prc10 | 0.0046 | 0.32 | 0.87 |
| Gait pace & rhythm | dominant frequency, vertical | V | 60sec | mean | frqV_60sec | -0.0044 | 0.31 | 0.85 |
| Gait pace & rhythm | cadence (frequency-based) |  | 60sec | mean | CadenceFreqency_60sec | -0.0044 | 0.31 | 0.85 |
| Gait pace & rhythm | dominant frequency, antero-posterior | AP | 30sec | Prc90 | frqAP_30sec_Prc90 | -0.0040 | 0.28 | 0.92 |
| Gait pace & rhythm | dominant frequency, vertical | V | 10sec | Prc10 | frqV_10sec_Prc10 | -0.0038 | 0.27 | 0.88 |
| Gait pace & rhythm | cadence (frequency-based) |  | 10sec | Prc10 | CadenceFreqency_10sec_Prc10 | -0.0038 | 0.27 | 0.88 |
| Gait pace & rhythm | dominant frequency, medio-lateral | ML | 60sec | Prc10 | frqML_60sec_Prc10 | 0.0034 | 0.24 | 0.87 |
| Gait pace & rhythm | cadence (time-based) |  | 60sec | Prc90 | CadenceTime_60sec_Prc90 | -0.0026 | 0.18 | 0.93 |
| Gait pace & rhythm | cadence (time-based) |  | 30sec | mean | CadenceTime_30sec | -0.0025 | 0.18 | 0.93 |
| Gait pace & rhythm | dominant frequency, medio-lateral | ML | 60sec | mean | frqML_60sec | 0.0025 | 0.18 | 0.87 |
| Gait pace & rhythm | cadence (time-based) |  | 10sec | mean | CadenceTime_10sec | -0.0020 | 0.14 | 0.92 |
| Gait pace & rhythm | cadence (time-based) |  | 10sec | Prc10 | CadenceTime_10sec_Prc10 | -0.0018 | 0.13 | 0.86 |
| Gait pace & rhythm | dominant frequency, antero-posterior | AP | 10sec | Prc90 | frqAP_10sec_Prc90 | -0.0017 | 0.12 | 0.88 |
| Gait pace & rhythm | dominant frequency, antero-posterior | AP | 10sec | mean | frqAP_10sec | -0.0017 | 0.12 | 0.92 |
| Gait pace & rhythm | dominant frequency, vertical | V | 10sec | mean | frqV_10sec | -0.0014 | 0.10 | 0.91 |
| Gait pace & rhythm | cadence (frequency-based) |  | 10sec | mean | CadenceFreqency_10sec | -0.0014 | 0.10 | 0.91 |
| Gait pace & rhythm | dominant frequency, medio-lateral | ML | 60sec | Prc90 | frqML_60sec_Prc90 | 0.0012 | 0.09 | 0.91 |
| Gait pace & rhythm | stride duration |  | 10sec | Prc10 | StrideTime_10sec_Prc10 | 0.0012 | 0.09 | 0.85 |
| Gait pace & rhythm | dominant frequency, medio-lateral | ML | 10sec | mean | frqML_10sec | -0.0011 | 0.08 | 0.96 |
| Gait pace & rhythm | dominant frequency, antero-posterior | AP | 60sec | mean | frqAP_60sec | -0.0011 | 0.08 | 0.84 |
| Gait pace & rhythm | step duration |  | 10sec | Prc10 | StepTime_10sec_Prc10 | 0.0011 | 0.08 | 0.85 |
| Gait pace & rhythm | stride duration |  | 60sec | mean | StrideTime_60sec | 0.0009 | 0.06 | 0.90 |
| Gait pace & rhythm | cadence (time-based) |  | 10sec | Prc90 | CadenceTime_10sec_Prc90 | -0.0009 | 0.06 | 0.88 |
| Gait pace & rhythm | step duration |  | 60sec | mean | StepTime_60sec | 0.0008 | 0.06 | 0.90 |
| Gait pace & rhythm | step duration |  | 10sec | mean | StepTime_10sec | 0.0006 | 0.04 | 0.92 |
| Gait pace & rhythm | cadence (time-based) |  | 60sec | mean | CadenceTime_60sec | -0.0004 | 0.03 | 0.92 |
| Gait pace & rhythm | dominant frequency, medio-lateral | ML | 30sec | Prc90 | frqML_30sec_Prc90 | -0.0004 | 0.03 | 0.88 |
| Gait pace & rhythm | stride duration |  | 10sec | mean | StrideTime_10sec | 0.0002 | 0.01 | 0.91 |
| Gait pace & rhythm | cadence (time-based) |  | 30sec | Prc90 | CadenceTime_30sec_Prc90 | 0.0001 | 0.00 | 0.92 |
| Spectral rhythmicity | dominant-peak width, medio-lateral | ML | 30sec | Prc90 | wdML_30sec_Prc90 | -0.0448 | 3.17 | 0.74 |
| Spectral rhythmicity | dominant-peak width, medio-lateral | ML | 30sec | mean | wdML_30sec | -0.0407 | 2.88 | 0.75 |
| Spectral rhythmicity | dominant-peak width, medio-lateral | ML | 10sec | mean | wdML_10sec | -0.0262 | 1.85 | 0.76 |
| Spectral rhythmicity | dominant-peak slope, medio-lateral | ML | 30sec | Prc90 | slpML_30sec_Prc90 | 0.0158 | 1.12 | 0.89 |
| Spectral rhythmicity | dominant-peak slope, medio-lateral | ML | 30sec | STD | slpML_30sec_STD | 0.0147 | 1.04 | 0.90 |
| Spectral rhythmicity | dominant-peak slope, medio-lateral | ML | 60sec | Prc90 | slpML_60sec_Prc90 | 0.0128 | 0.90 | 0.88 |
| Spectral rhythmicity | dominant-peak slope, medio-lateral | ML | 60sec | STD | slpML_60sec_STD | 0.0120 | 0.85 | 0.87 |
| Spectral rhythmicity | dominant-peak slope, medio-lateral | ML | 30sec | Prc10 | slpML_30sec_Prc10 | 0.0113 | 0.80 | 0.85 |
| Spectral rhythmicity | dominant-peak slope, medio-lateral | ML | 10sec | Prc10 | slpML_10sec_Prc10 | 0.0075 | 0.53 | 0.85 |
| Spectral rhythmicity | dominant-peak slope, medio-lateral | ML | 10sec | Prc90 | slpML_10sec_Prc90 | 0.0053 | 0.38 | 0.84 |
| Spectral rhythmicity | dominant-peak amplitude, medio-lateral | ML | 60sec | STD | ampML_60sec_STD | 0.0050 | 0.36 | 0.84 |
| Spectral rhythmicity | dominant-peak amplitude, medio-lateral | ML | 30sec | Prc90 | ampML_30sec_Prc90 | 0.0039 | 0.27 | 0.85 |
| Spectral rhythmicity | dominant-peak amplitude, medio-lateral | ML | 30sec | STD | ampML_30sec_STD | 0.0037 | 0.26 | 0.85 |
| Spectral rhythmicity | dominant-peak slope, medio-lateral | ML | 10sec | STD | slpML_10sec_STD | -0.0002 | 0.01 | 0.85 |
| Gait variability | step-length CV |  | 10sec | Kurtosis | CVSteplength_10sec_Kurtosis | 0.0334 | 2.37 | 0.97 |
| Gait variability | stride-time CV |  | 10sec | STD | CVStrideTime_10sec_STD | -0.0259 | 1.83 | 0.78 |
| Gait variability | stride-time CV |  | 10sec | Kurtosis | CVStrideTime_10sec_Kurtosis | 0.0241 | 1.71 | 0.82 |
| Gait variability | step-time CV |  | 10sec | Kurtosis | CVSteptime_10sec_Kurtosis | 0.0178 | 1.26 | 0.81 |
| Gait variability | stride-time CV |  | 10sec | Skewness | CVStrideTime_10sec_Skewness | 0.0169 | 1.20 | 0.76 |
| Postural transitions | transition RMS jerk |  |  | mean | TransitionRmsJerk | -0.0510 | 3.61 | 0.83 |
| Postural transitions | transition RMS jerk (daily) |  |  | mean | TransitionRmsJerk_Day | -0.0456 | 3.22 | 0.83 |
| Postural transitions | transition minimum acceleration |  |  | mean | TransitionMinAccl_Day | 0.0213 | 1.51 | 0.86 |
| Daily activity | peak activity index |  |  | mean | PeakActivityIndex_StepsPerMin | 0.0212 | 1.50 | 0.79 |
| Daily activity | total movement (summed SVM) |  |  | mean | SumSVM | -0.0210 | 1.48 | 0.79 |
| Daily activity | steps in longest bouts (daily) |  |  | mean | NumberOfStepsInTheLongestBouts_Day | 0.0143 | 1.01 | 0.83 |
| Daily activity | activity in most active 10 h |  |  | mean | M10 | -0.0114 | 0.81 | 0.87 |
| Daily activity | other-activity time per day |  |  | mean | OtherTime_Day | -0.0114 | 0.80 | 0.86 |
| Daily activity | light physical activity time |  |  | mean | LIPA | -0.0089 | 0.63 | 0.82 |
| Daily activity | steps in longest bouts |  |  | mean | NumberOfStepsInTheLongestBouts | 0.0061 | 0.43 | 0.88 |
| Daily activity | walking bouts >120 s per day |  |  | mean | NumBouts_above120sec_Day | -0.0003 | 0.02 | 0.87 |
| Gait asymmetry | step asymmetry, medio-lateral | ML | 60sec | STD | stepAsymML_60sec_STD | 0.0304 | 2.15 | 0.79 |
| Gait asymmetry | step asymmetry, medio-lateral | ML | 60sec | Prc90 | stepAsymML_60sec_Prc90 | 0.0191 | 1.35 | 0.90 |

**Supplementary Table S2. Characteristics of prodromal participants in other NSD stages.** PPMI prodromal participants at their first recording whose NSD-ISS stage was NSD 1, 3, 4, 5 or unstaged (n = 43). Values are median [interquartile range], or n (%); the number with available data is given where incomplete. Descriptive only, no statistical comparisons were made. These participants contribute to the DPI calibration and Figure 1, but not to the stage-specific, DaT or longitudinal analyses.

| **Variable** | **NSD 1 (n=3)** | **NSD 3 (n=10)** | **NSD 4 (n=11)** | **NSD 5 (n=1)** | **Unstaged (n=18)** | **BeaT GBA1 relatives (n=166)** | **BeaT LRRK2 relatives (n=150)** |
| --- | --- | --- | --- | --- | --- | --- | --- |
| Age, yr | 71.6 [63.8, 74.1] | 71.8 [67.4, 74.0] | 66.2 [62.5, 68.4] | 65.9 | 70.4 [64.5, 73.6] (n=17) | 50.0 [44.0, 61.8] | 47.5 [44.0, 58.0] |
| Female, n (%) | 0 (0%) | 3 (30%) | 8 (73%) | 0 (0%) | 10 (56%) | 100 (60%) | 80 (53%) |
| Education, yr | 18.0 [17.5, 19.0] | 17.0 [15.2, 18.0] | 16.0 [13.8, 16.0] (n=10) | 14.0 | 18.0 [16.0, 19.8] | 14.5 [14.5, 18.5] | 14.5 [14.5, 18.5] |
| MoCA | 25.0 [24.5, 26.0] | 26.0 [25.0, 27.0] | 26.0 [26.0, 26.8] (n=10) | 24.0 | 25.0 [23.2, 26.0] | 26.0 [24.0, 28.0] | 27.0 [25.0, 29.0] |
| MDS-UPDRS Total | 6.0 [5.5, 7.0] | 13.5 [7.2, 16.0] | 29.0 [23.8, 37.5] (n=10) | 38.0 | 15.0 [8.2, 23.5] | 2.0 [0.0, 4.0] | 2.0 [1.0, 6.0] |
| MDS-UPDRS Part I | 4.0 [3.0, 4.5] | 5.5 [5.0, 6.8] | 16.5 [13.8, 19.8] (n=10) | 17.0 | 7.0 [4.5, 10.8] | - | - |
| MDS-UPDRS Part II | 0.0 [0.0, 0.5] | 2.5 [0.2, 5.0] | 5.0 [4.0, 10.2] (n=10) | 4.0 | 2.0 [0.0, 3.0] | - | - |
| MDS-UPDRS Part III | 3.0 [2.0, 3.0] | 1.5 [1.0, 6.5] | 6.0 [2.2, 10.2] (n=10) | 17.0 | 6.5 [0.0, 11.0] | - | - |
| UPSIT | 24.0 [21.5, 26.5] | 17.0 [14.0, 20.0] | 22.0 [17.5, 26.2] (n=10) | 12.0 | 20.5 [17.5, 25.8] | - | - |
| RBDQ | 6.0 [4.0, 7.5] | 9.0 [5.0, 10.0] | 12.5 [8.2, 13.0] (n=10) | 9.0 | 5.0 [2.0, 8.8] | 1.0 [0.0, 3.0] (n=164) | 1.0 [0.2, 3.0] (n=146) |
| DAT putamen SBR (bilateral mean) | 1.6 [1.4, 2.0] | 1.3 [1.0, 1.6] | 1.0 [0.8, 1.2] (n=7) | 1.3 | 1.6 [1.1, 1.7] (n=17) | - | - |

**Supplementary Figure S1. DPI across the NSD spectrum, with Non-NSD participants split by baseline DaT status** DPI at first recording across the NSD spectrum (PPMI prodromal participants; HC and PD from PPMI and BeaT), shown for DPI 35–65. Arrows give the number of participants outside this range. Within the Non-NSD group, coloured lines mark the medians of participants with normal DaT (blue) and DaT deficit (purple) at baseline.

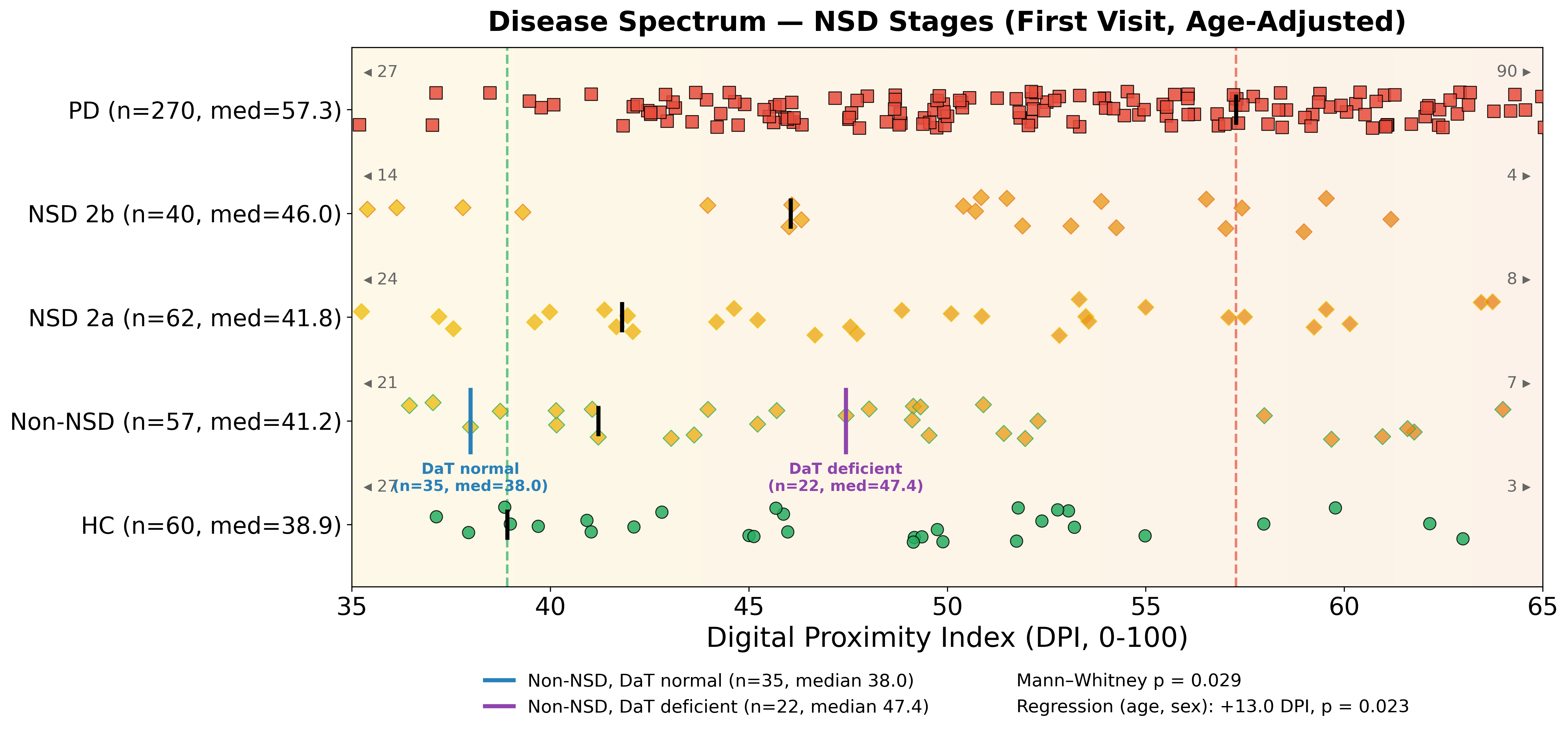

**Supplementary Table S3. Association of DPI and MDS-UPDRS Part III with dopaminergic denervation**
Pearson (r) and Spearman (ρ) correlations of DPI and of MDS-UPDRS Part III with bilateral putamen SBR, with two-sided p-values, computed pooled and within each prodromal stage. DPI is taken from each participant's first wearable recording and SBR from their earliest available DaT scan. Analyses are restricted to PPMI participants. Because higher DPI and higher MDS-UPDRS Part III indicate greater impairment while lower SBR indicates greater denervation, a negative correlation is the expected direction. Pooled estimates across all groups are confounded by stage, the stage-adjusted rows residualize both variables on stage indicators before correlating. Within prodromal participants, DPI was associated with SBR and remained so after stage adjustment. whereas MDS-UPDRS Part III was not. Stage-level p-values are uncorrected for multiple comparisons.

| **Scope** | **n** | **DPI vs SBR, r (p)** | **ρ (p)** | **n** | **MDS-UPDRS III vs SBR, r (p)** | **ρ (p)** |
| --- | --- | --- | --- | --- | --- | --- |
| All groups (pooled) | 189 | −0.30 (<0.001) | −0.34 (<0.001) | 176 | −0.48 (<0.001) | −0.44 (<0.001) |
| Prodromal (pooled) | 142 | −0.23 (0.005) | −0.26 (0.002) | 136 | −0.12 (0.15) | −0.16 (0.065) |
| Prodromal (stage-adjusted) | 142 | −0.22 (0.011) | −0.24 (0.004) | 136 | −0.10 (0.25) | −0.14 (0.10) |
| Non-NSD | 56 | −0.28 (0.035) | −0.31 (0.018) | 55 | −0.15 (0.29) | −0.17 (0.21) |
| NSD 2a | 52 | −0.04 (0.75) | −0.01 (0.94) | 50 | +0.04 (0.76) | +0.01 (0.95) |
| NSD 2b | 34 | −0.35 (0.041) | −0.35 (0.042) | 31 | −0.20 (0.28) | −0.19 (0.31) |

**Supplementary Table S4. Progression signal of DPI compared with established Parkinson's disease endpoints**

Mean within-participant change (μΔ) over the stated horizon, its ANCOVA-adjusted SD (σ_ANC, adjusted for baseline value), and the resulting signal-to-noise ratio (SNR = μΔ / σ_ANC, a standardized effect size) for each endpoint in the prodromal NSD 2a+2b cohort.

| **Endpoint** | **Horizon** | **n** | **μΔ** | **σ_ANC** | **SNR** |
| --- | --- | --- | --- | --- | --- |
| DPI | 1-year | 44 | +7.54 | 14.49 | +0.52 |
| DPI | 2-year (projected) | 44 | +15.08 | 14.49 | +1.04 |
| MDS-UPDRS Part III | 1-year | 1,022 | +1.57 | 5.15 | +0.31 |
| MDS-UPDRS Part III | 2-year | 701 | +2.79 | 6.31 | +0.44 |
| DaT putaminal SBR | 1-year | 959 | −0.061 | 0.161 | −0.38 |
| DaT putaminal SBR | 2-year | 680 | −0.102 | 0.167 | −0.61 |

**Supplementary Figure S2. Sensitivity of the 2-year sample-size projection to assumptions about DPI variance and DPI–DaT correlation**

Power as a function of sample size per arm for four candidate trial endpoints, across a 4 × 4 grid of assumptions. Rows vary the factor by which the DPI change SD grows from one to two years. Columns vary the assumed correlation between DPI change and DaT putamen SBR change, which governs the benefit of combining them. Curves show DPI alone (projected 2-year, SD scaled by the row factor), DPI combined with DaT as a disjunctive co-primary, MDS-UPDRS Part III alone, and MDS-UPDRS Part III combined with DaT. The two MDS-UPDRS Part III series use observed 2-year change and are therefore identical in every panel, serving as a fixed reference.

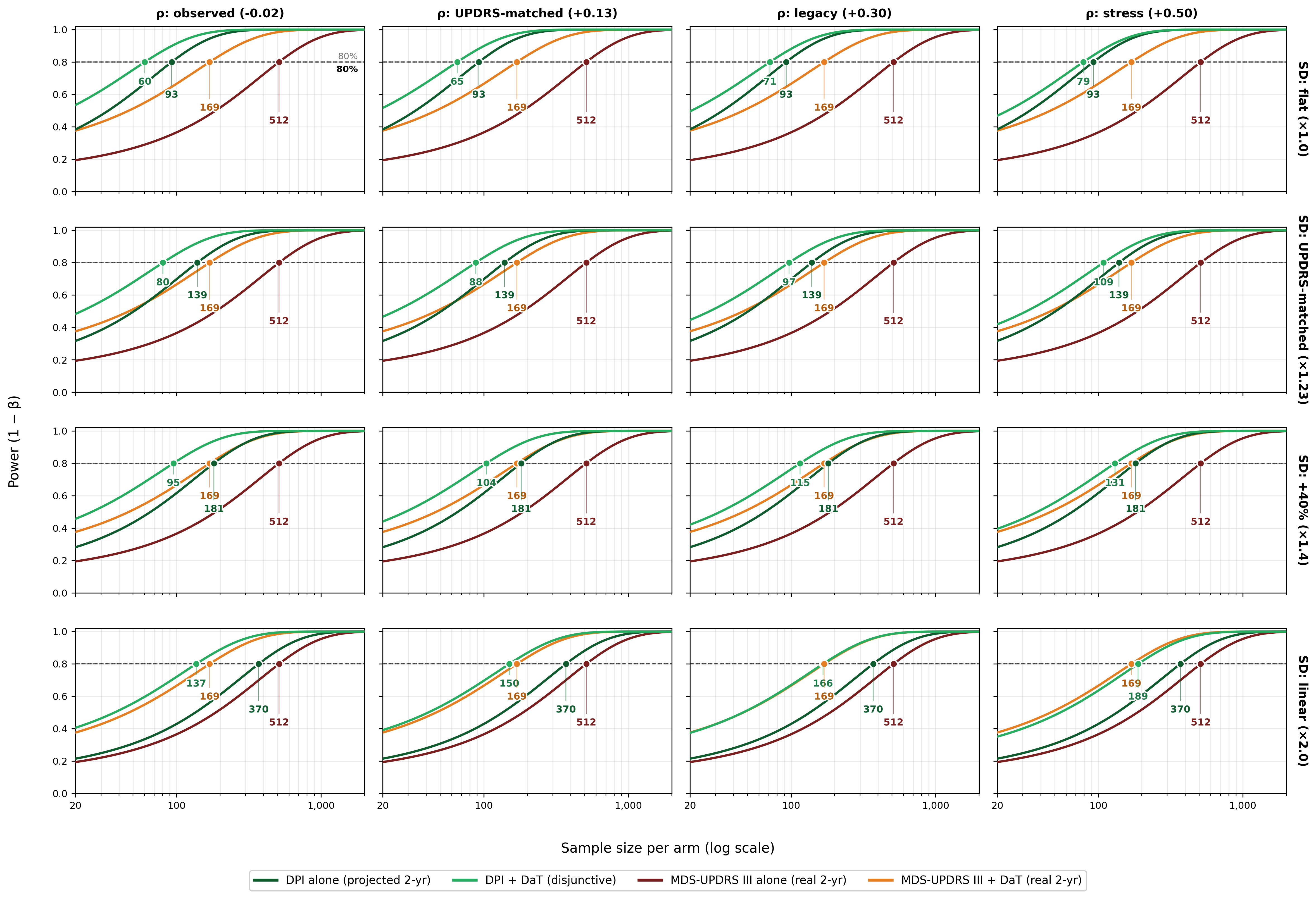

**Supplementary Table S5. Stability of DPI change variability across follow-up intervals**

ANCOVA-adjusted SD of DPI change (σ_ANC, the residual SD of change regressed on baseline DPI) at follow-up windows of approximately 1, 2, 3 and 4 years, in the BeaT at-risk relatives cohort. Each participant contributes the pair formed by their first recording and their first subsequent recording falling within the window. The windows comprise largely distinct participants (28 of 144 appear in more than one window and none in all four), so the four estimates are approximately independent. This supports the stable-variance assumption underlying the 2-year DPI projection.

| **Window** | **n** | **σ_ANC** |
| --- | --- | --- |
| ~1 yr | 27 | 17.50 |
| ~2 yr | 39 | 16.40 |
| ~3 yr | 40 | 17.27 |
| ~4 yr | 76 | 15.55 |
